# “*Health equity was not at the forefront”:* Characterizing the role of Health Equity in COVID-19 to support pandemic preparedness

**DOI:** 10.64898/2026.12.22.26371148

**Authors:** Christine Fahim, Sierra J. Sweet, Lames Danok, Jamie M. Boyd, Claire R. Gapare, Adrienne K. Chan, Antoinette Handley, Sulaiman Lakoh, Stephen Sevalie, Beate Sander, Sharon E. Straus, Stefan D. Baral, Sharmistha Mishra

## Abstract

**Background:** In a pandemic response, operationalizing health equity means that policies and resources address disproportionate risks of infection, of disease, and of onward transmission. To facilitate pandemic preparedness in Canada, this study evaluated how public health policies aligned with disproportionate risks in response to a recent emergent infectious disease pandemic.

**Methods:** We conducted a comparative case study. Between May 2024 and March 2025, we conducted semi-structured interviews with decision-makers, advisors, and community representatives involved in COVID-19 public health measure or vaccine policy development or implementation in Ontario. Data were analyzed thematically to describe the response; identify perceptions of health equity; barriers and facilitators to integrating equity into health policy; and suggestions for future public health emergency preparedness.

**Results:** We interviewed 60 participants. Health equity was perceived as broadly important but inconsistently operationalized. Participants perceived health equity as being considered reactively rather than proactively, particularly for early public health measures, which were commonly implemented as “one-size-fits-all” policies. The vaccine response demonstrated the benefits of shifting towards equity-rooted policy design and implementation. Health equity integration was hindered by data gaps, underuse of public health expertise, lack of community engagement, unclear governance, and lack of implementation planning; these gaps were exacerbated by structurally inequitable systems. Facilitators to health equity integration in policy included equity-oriented leadership, public health expertise, strong data systems, flexible resources, trusted community partnerships, cross-sector collaboration and local decision-making. **Interpretation:** Equity considerations were often introduced after disparities became visible. Preparedness should specify how equity principles can be operationalized at emergency onset.

## INTRODUCTION

Pandemics are shaped by health inequities. Experience from previous pandemics, including ongoing infectious diseases such as HIV and tuberculosis and re-emergent outbreaks such as SARS and H1N1 highlighted the need for stronger public health infrastructure, preparedness, data systems, community engagement, and responses prioritized and tailored to populations facing disproportionate infection risks.^1–7^ Thus, principle that universal pandemic measures must be accompanied by prioritized and targeted supports was well established before COVID-19.^8–10^ While responses to chronic infectious disease pandemics have benefitted from years of accumulated evidence and experience on an equitable response, processes of equitable decision-making in rapidly emergent pandemics such as COVID-19 are challenged by limited reliable data and understanding of transmission and population-level risks. This uncertainty makes it important to examine how early decisions were made and how health equity considerations were incorporated into the rapidly evolving response.

In Ontario, as elsewhere, COVID-19 was shaped by health inequities. Longstanding social, socioeconomic, and structural inequities meant that COVID-19 disproportionately affected racialized communities, low-income populations and those living in high-density neighbourhoods, Indigenous peoples, essential and precarious workers^11^, and others, including older adults, people experiencing homelessness, and people with disabilities and chronic health conditions.^11–17^ Canada’s decentralized public health system meant that COVID-19 policy decisions were largely made at level of the provinces and territories and municipalities, with actors at multiple levels. Ontario was also the only province to explicitly develop a policy to prioritize vaccines to neighbourhoods experiencing the highest rates of COVID-19.^18^ Ontario, therefore, offers an important case for examining the extent to which established health equity considerations were translated into COVID-19 policy development and implementation, while generating lessons applicable beyond a single province.^19, 20^

We conducted a comparative case study to examine the extent to which health equity was considered in developing and implementing two central components of Ontario’s COVID-19 response^21^: early public health measures, including masking and gathering restrictions, and vaccine prioritization, allocation and rollout. Our objectives were to characterize how equity considerations were understood and applied, identify barriers and facilitators to their integration, and develop lessons for future preparedness. We aim to inform systems, governance, and implementation processes that can support faster and more effective responses for populations facing disproportionate risks.

## METHODS

### Study Design

We conducted a comparative case study in Ontario, Canada, guided by Bartlett and Vavrus’s methodology.^23^ Policies and actors in each case are not treated as ‘static’ as approach recognizes that events and actors across cases are connected and influence one another. The study is reported in accordance with the Consolidated Criteria for Reporting Qualitative Research (COREQ).^22^

### Sampling

We used a purposive and snowball sampling approach.^23^ An initial list of potential participants was generated by the project team and steering committee (composed of provincial and municipal policymakers, public health and clinical experts). Subsequent participants were recruited using snowball sampling. We employed a maximum variation sampling approach to include diverse actors at the municipal and provincial levels and included some federal participants to provide national context.

### Eligibility Criteria

We recruited decision-makers, advisors, or community representatives involved in COVID-19 policy development or implementation between January 1, 2020, and May 31, 2022. Decision-makers were individuals who developed or led public health policies (e.g., elected officials or senior public health leaders). Advisors were individuals who provided recommendations to decision-makers (e.g., provincial public health representatives and municipal public health unit leads). Community representatives included organizations supporting communities disproportionately affected due to individual, social or structural factors (e.g., shelters, long-term care organizations, unions for frontline workers, non-profits serving marginalized and minority populations). Participants were required to provide informed consent and be comfortable communicating in English.

Individuals representing Indigenous communities were not included in this study, as our team did not have the partnerships, resources, and expertise to conduct this work in a meaningful and ethically sound way. However, it is important to note that Indigenous leadership and sovereignty in designing and implementing both public health measures and vaccines comprised a vital part of the response in Ontario.^24, 25^

### Recruitment

Participants were recruited using professional networks, LinkedIn, and publicly available contact information. Invitation letters were sent via email or using phone calls, with up to three follow-up reminders.^26^ Community organization participants were compensated.

### Data Collection

Semi-structured interviews were conducted in English virtually via Zoom by a research scientist (CF, PhD) or research coordinator (CRG, MScPH) trained in qualitative methods. Guides were anchored in the World Health Organization’s definition of health equity.^27^ We explored whether participants perceived health equity to be considered in the development and implementation of the exemplar public health policies; barriers and facilitators to health equity integration; and recommendations for future pandemic response. Guides were reviewed by the steering committee, piloted, and revised prior to data collection.

Interviews were conducted between May 2024 and March 2025 and were scheduled for 60 minutes. Each interview included an interviewer (CF, CRG) and a note taker (SJS, LD). Verbal informed consent was obtained, and participants were assured of confidentiality and their right to withdraw at any time without consequence. We aimed to achieve theme saturation across participant types (role; provincial vs. municipal). Interviews were recorded, transcribed verbatim using NVivo Transcription^28^, verified for accuracy, shared with participants for member checking, and de-identified before analysis. Field notes were recorded by the interviewers.

### Data Analysis

Demographic data were summarized descriptively. Participants were organized by actor type (decision-maker, advisor, community representative) and government level (municipal / provincial / federal). Transcripts were analyzed thematically using open and axial coding to identify core categories and patterns in the data.^29^ Following open coding of four transcripts and review of the field notes, two researchers (CRG, SJS) independently coded four transcripts to develop a codebook, resolving discrepancies through discussion with a senior reviewer (JMB, CF) available as an arbiter (Supplementary File 2). Inter-rater reliability was assessed using NVivo software. Twenty-percent (n=12) of transcripts were independently double-coded and compared for inter-rater reliability with a minimum threshold of κ ≥0.70; the remainder of the interviewers 80% (n=44) were single-coded and reviewed by a second coder.

Data display matrices were used to facilitate across-case comparisons.^30^ Themes were categorized by actor type and level, and preliminary findings were reviewed with the steering committee. Themes detailing participant recommendations on strengthening pandemic response were collapsed across the cases. Exemplar quotes are provided in the results to illustrate themes.^31^

### Ethics

Ethics approval was obtained from Unity Health Toronto Ethics Review Board. (Study number 23-252). See Supplementary File 1 for reflexivity statement.

## RESULTS

We invited 132 individuals (11 decision-makers, 62 advisors, and 59 community representatives) to participate. We interviewed 60 participants (45% response rate); 35 (58%) were decision-makers and advisors and 25 (42%) were community representatives. Twelve (20%), 16 (26.7%), and 32 (53.3%) participants represented the federal, provincial, and municipal levels, respectively.

### Perceptions of health equity integration into COVID-19 policies

Participants broadly defined health equity as ensuring that all individuals and communities have fair opportunities to achieve optimal health outcomes. Decision-makers and advisors described the importance of addressing systemic barriers, including racism, colonialism, and broader social determinants of health. Community representatives associated health equity with considering lived experience, providing culturally responsive service and patient-centered care.

#### Health equity was considered, but reactively rather than in an anticipatory manner

Decision-makers and advisors described an evolving and increasingly explicit integration of health equity into Ontario’s COVID-19 policies. Health equity considerations were discussed early on as public health measures were developed, however, these considerations were not integrated systematically, through a structured process, nor guided by a framework. Public health measures were perceived as “blunt instruments” (Advisor, Municipal, A13), designed to maximize collective impact on transmission rather than account for differential effects across populations. As one participant reflected,

> *“when we first started implementing things, health equity was not at the forefront… it was kind of there, but it became more systematic a little bit later on when…the unintended consequences…and who is being impacted more [became visible]”* (Decision-maker, Municipal, DM02).

This sentiment was also expressed by provincial advisors, with one participant stating, “*at the beginning, no, there wasn’t an explicit equity lens applied”* (Advisor, Provincial, A06).

Community representatives also confirmed this and characterized pandemic policies as reactive after inequities had emerged, rather than anticipatory,

> *[Public health measures] were, like, one size fits all…I think, at first, [it was] a singular approach…And treating everybody the same, and not doing that mitigation for ‘what do the more vulnerable populations need?”* (Community Representative, Federal, CR17).

Some participants noted that despite decision makers’ “expressed kind of commitment” to health equity, (Advisor, Provincial, A05), it was treated as “a bit of an afterthought” and was not consistently reflected in policy decisions, as seen below,

> *“I think health equity was considered as the government was made to consider it… they responded as they were forced to respond”* (Community Representative, Federal, CR19).

Other advisors were more critical and suggested that in some cases equity was “100% neglected” until concerns were raised by community groups, and even then, said health equity integrations happened in an ad-hoc manner.

#### The lived realities of people experiencing structural inequities were not sufficiently considered and represented

Community representatives highlighted that the public health measures disproportionately impacted communities experiencing structural and historical inequities, such as institutionalized racism. Examples included Black communities’ fears of being over-policed when travelling to work in public, long-term care home visitation restrictions, which left some residents to die without their loved ones present, and increased risks of intimate partner violence among women confined to home. Participants felt that many of these consequences were foreseeable and described a lack of policy implementation considerations as undermining the effectiveness of the measures to achieve ‘transformative equity gains’ (Advisor, Municipal, A11).

Some participants described policymakers as “a little tone deaf” to these lived realities, and participants across all groups acknowledged the persistent lack of diversity (both in demographics and in lived experience) in decision-making spaces as an ongoing limitation to health equity integration. Despite the existence of formal equity, diversity, and inclusion policies within government agencies, participants noted that leaders and advisory tables did not reflect the diversity of communities most affected by the pandemic as described below,

> *“The people who are sitting at those decision-making tables are not necessarily reflective of people who are coming from those communities or have awareness in terms of what their everyday lived experiences might be and the challenges that they have”* (Advisor, Provincial, A05).

#### Public health expertise was overshadowed by political decision-making

Participants described health equity as being ‘at odds’ with political pressures. A consistent theme across groups was the perception that decision-makers ultimately overlooked public health expertise, giving way to political and public pressure. One participant noted that this diverted focus from pre-established, evidence-based, and equity-rooted pandemic preparedness and emergency protocols, as demonstrated in the following quotes,

> *“People in decision-making positions thought they were likely making the best decision. But I don’t believe they were listening to all the information provided by the public health experts…expertise was provided by all the different sectors…education, employment, transit [abbreviated to list sectors]…all these other groups had competing demands…but from an equity lens, I feel like they could have listened to public health a little bit more for those decisions”* (Advisor, Municipal, A27)
>
> *“Around vaccines…there was a taskforce of [name retracted] and there was no public health physician on the taskforce…public health does have a population view in my mind and understands mass vaccination but also equity of who should be vaccinated. And that wasn’t the perspective that was there” (*Advisor, Municipal, A29)

One participant described an ‘epistemological trespassing’ in public health by other medical specialties who had a more prominent public voice and persona, giving them more influence with decision-makers,

> *“…other medical specialties who think they know how to do public health, but they don’t. and they were actually imparting some pretty harmful advice. But they actually had the government’s ear…we need to really tackle that old adage and really be respectful and mindful that there’s people who do this day-in and day-out, have trained for years and years for it and know what they’re doing, instead of someone who’s flashy and on TV all the time, right? So, but unfortunately, that’s how this government operated. It was more like who do we like versus what they actually know”* (Advisor, Municipal, DM01)
>
> “We have a country full of ministers of health who actually have absolutely no health background. So we have people who are making decisions about provincial health who don’t have any training in health. And then we have chief medical officers of health provincially who do have that medical training, and they aren’t listened to” (Community Representative, Federal, CR14)

#### The initial absence of health equity considerations in the initial vaccine response exposed health inequities; its subsequent integration rapidly reduced disparities and was a notable success

Participants noted that health equity was more prominently considered for COVID-19 vaccine prioritization and allocation compared to public health measures. They attributed much of this to the national vaccine prioritization framework^32^, which was informed by an equity matrix that considered ethics, equity, and burden of disease as central tenets. Accordingly, the framework prioritized older adults, long-term care homes, and other congregate settings who faced a disproportionate severity risk, health care workers who were perceived to have increased occupational risks, and Indigenous communities by recognizing historically unequal access. Advisors identified missed opportunities in equitable resource allocation, such as the prioritization of lower-risk hospital-based health workers over adults in low-income, densely-populated neighbourhoods with increased risk of transmission, as seen in the following quote,

> *“[there was] a huge debate about who got on those [priority] lists as first. Right? And you know, should the administrator in the hospital get on it first than a community member that was racialized or poor, we didn’t have those discussions…we had to follow the list that was generated provincially, we couldn’t make up our list”* (Advisor, Municipal, A16)

Participants highlighted that the first version of the vaccine prioritization guidance (November 2020) did not prioritize racialized and marginalized population; this was added in the third iteration (February 2021) and included individuals facing social or structural inequities.^32–34^ Participants also described vaccine delivery gaps, where maximizing population coverage took precedence over need,

> *“how do you vaccinate as many people as possible and the fastest way possible?”* (Advisor, Municipal, A24).
>
> *“I don’t think there was a lot of thought given to equity upfront, given that it was really just a priority that we have large shipments of vaccines we need to start delivering…people who had greater barriers to accessing vaccination were a little bit lost in the shuffle”* (Advisor, Municipal, A21)

Participants observed that seemingly ‘neutral’ universal policies, such as first-come, first-serve bookings, resulted in advantaged populations obtaining early access over others. As disparities in vaccine access became apparent through emerging data, allocation shifted from a per-capita approach towards a geographically targeted strategy. Nearly all participants identified this transition as one of the notable successes of the vaccine response. Coordination between governments and community organizations was viewed as instrumental in reducing vaccine access gaps among populations at greatest risk. Community representatives highlighted the benefits of community advisory committees, dedicated public meetings, and targeted engagement with faith-based and racialized communities. Participants positively acknowledged decision-makers who asked ‘*how can we best help*?’ and deferred to communities and public health units to make tailored, context-informed decisions,

> *“It was extraordinary in that it was the first time I saw an opening up of government receptivity to innovation from the communities…They knew they had a problem, with no strategy in the communities where COVID was spreading quickly. There was something about the firsthand voices of the community members saying, ‘we want to protect ourselves and we want to protect the people in our community. We don’t have the resources and tools. We know what would work. We don’t have the flexibility. But here’s what could make a difference.’ Those things really, I think, made a significant difference.”* (Community Representative, Municipal, CR03)

In particular, participants praised the province’s *High Priority Community Strategy*, which funded community ambassadors to support vaccine uptake and distribute personal protective equipment and rapid antigen tests within underserved communities.

#### Barriers and Facilitators to Health Equity Integration into Policy Development and Implementation

Participants identified barriers at the individual level (e.g., decision-makers who were unrepresentative of affected communities), though most barriers were at the organizational (e.g., limited disaggregated data, unused prior lessons and pandemic plans, fragmented communication and governance, weak community relationships, and poor accountability) and system levels (including structural inequities, mistrust, public health underinvestment). Facilitators to health equity integration into policy and implementation included available infrastructure; community engagement and collaboration; accountability, transparency and trust; decision-making decentralization and flexibility; reliance on public health expertise; and pre-established governance and collaboration structures. A total of 10 barriers (Table 1) and 11 facilitators (Table 2) were identified using the exemplar policies.

**Table 1:**
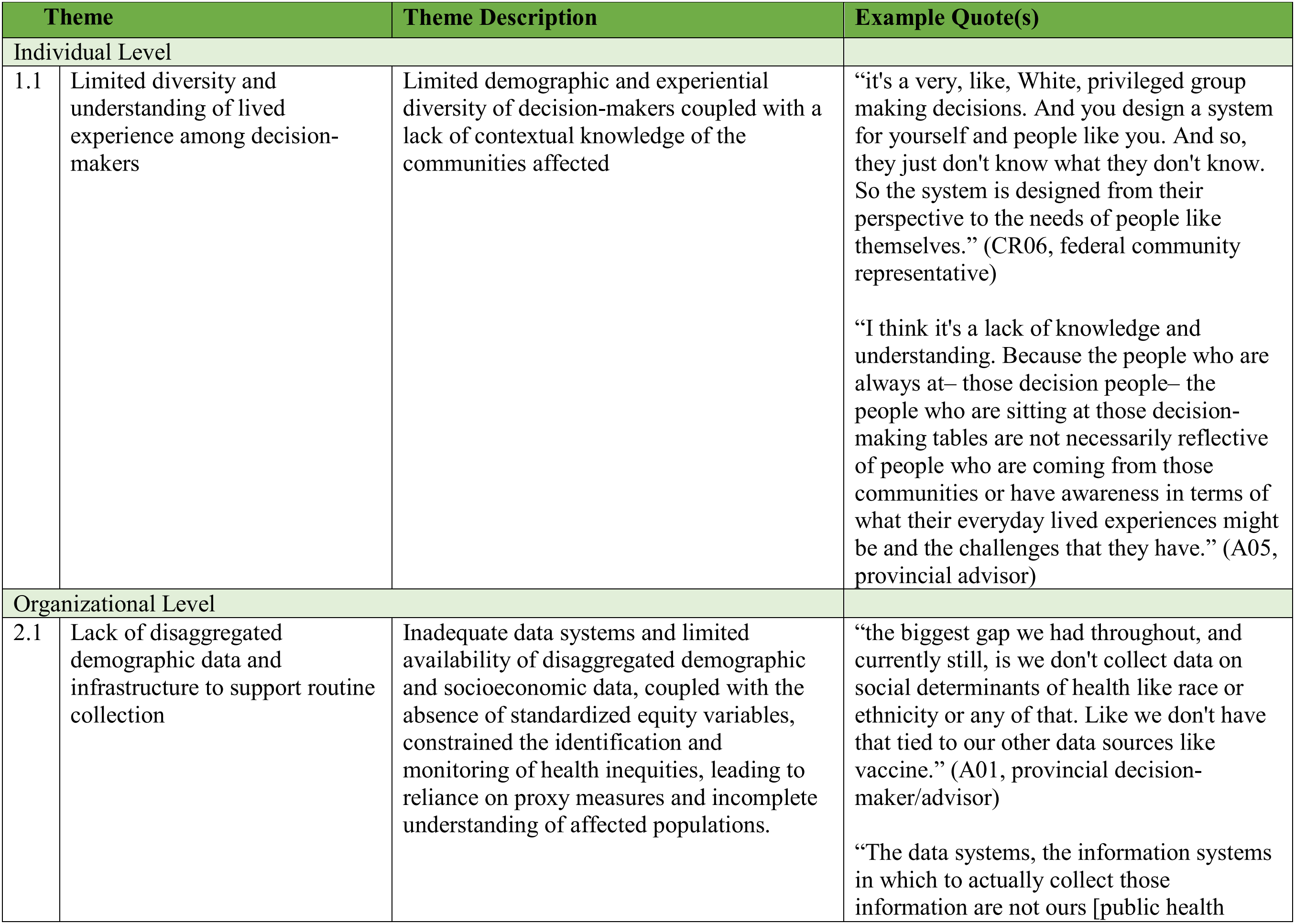
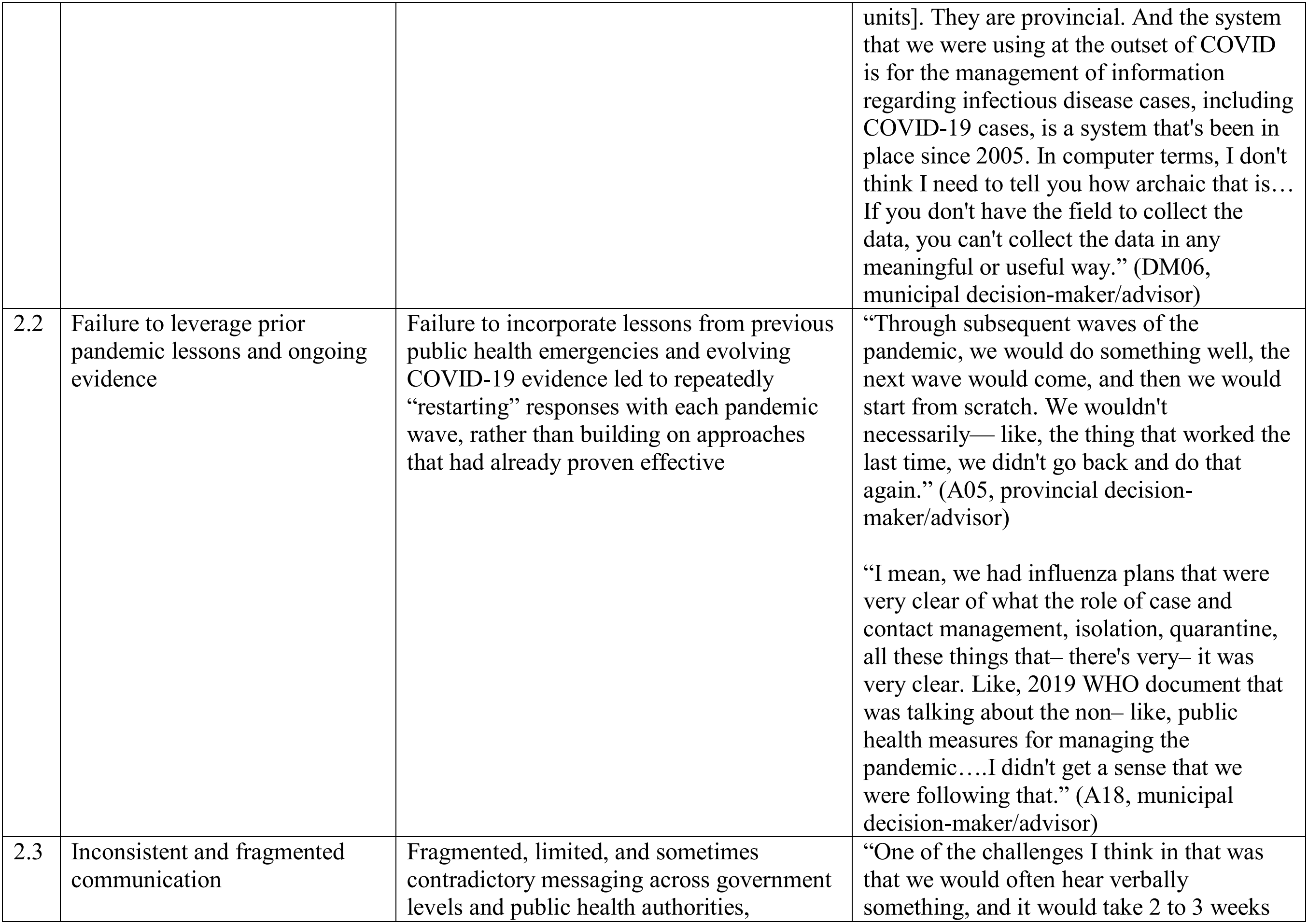
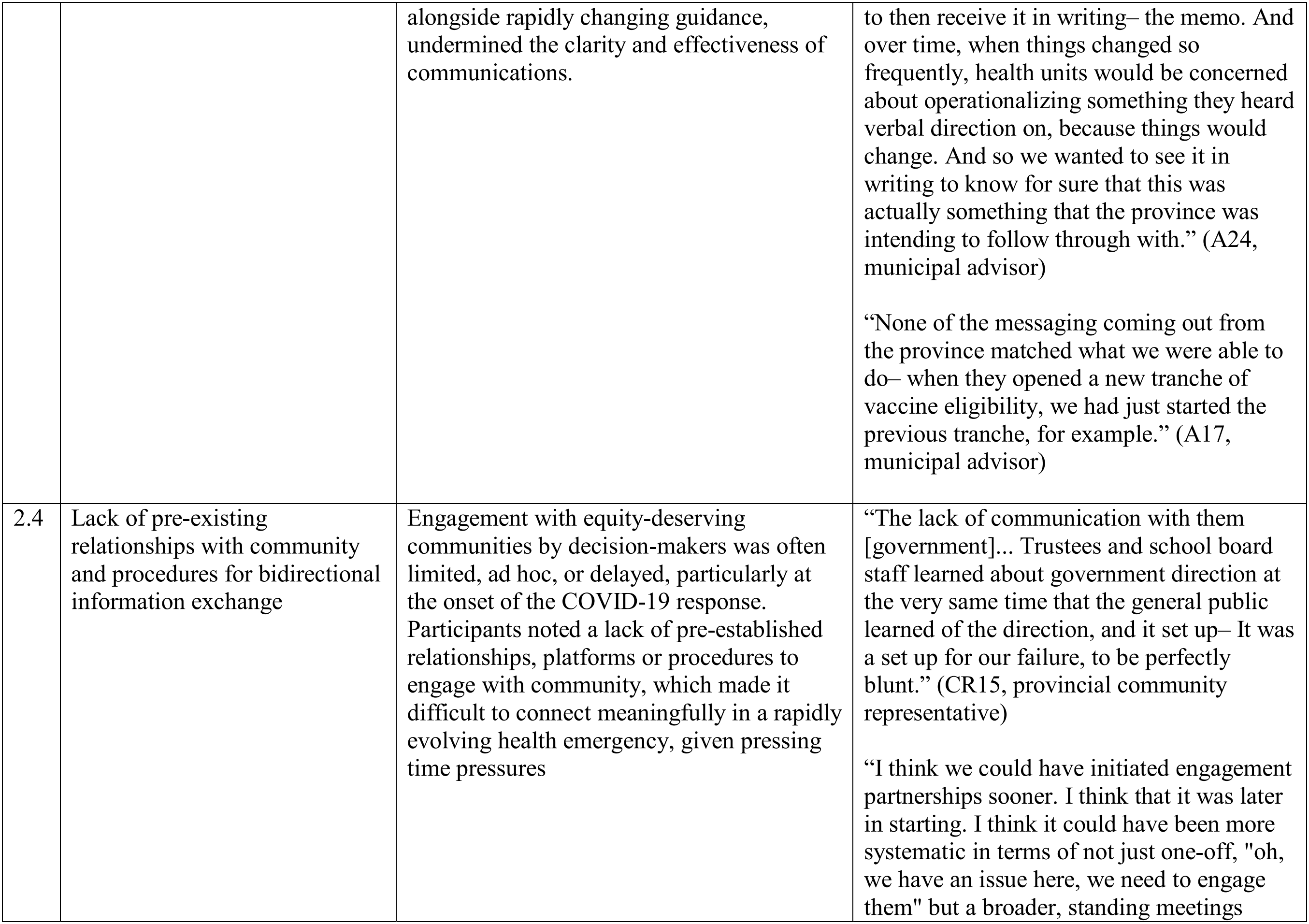
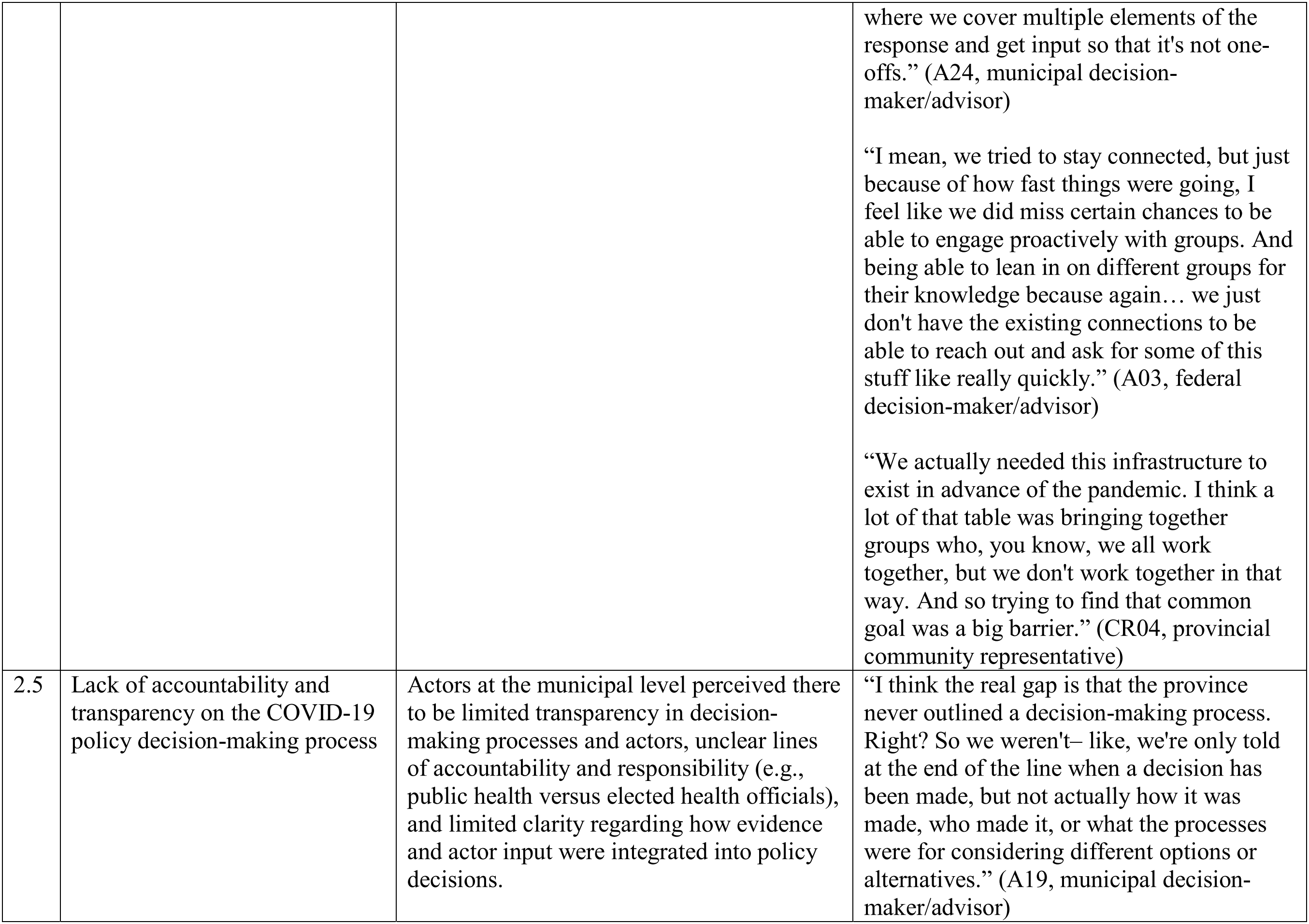
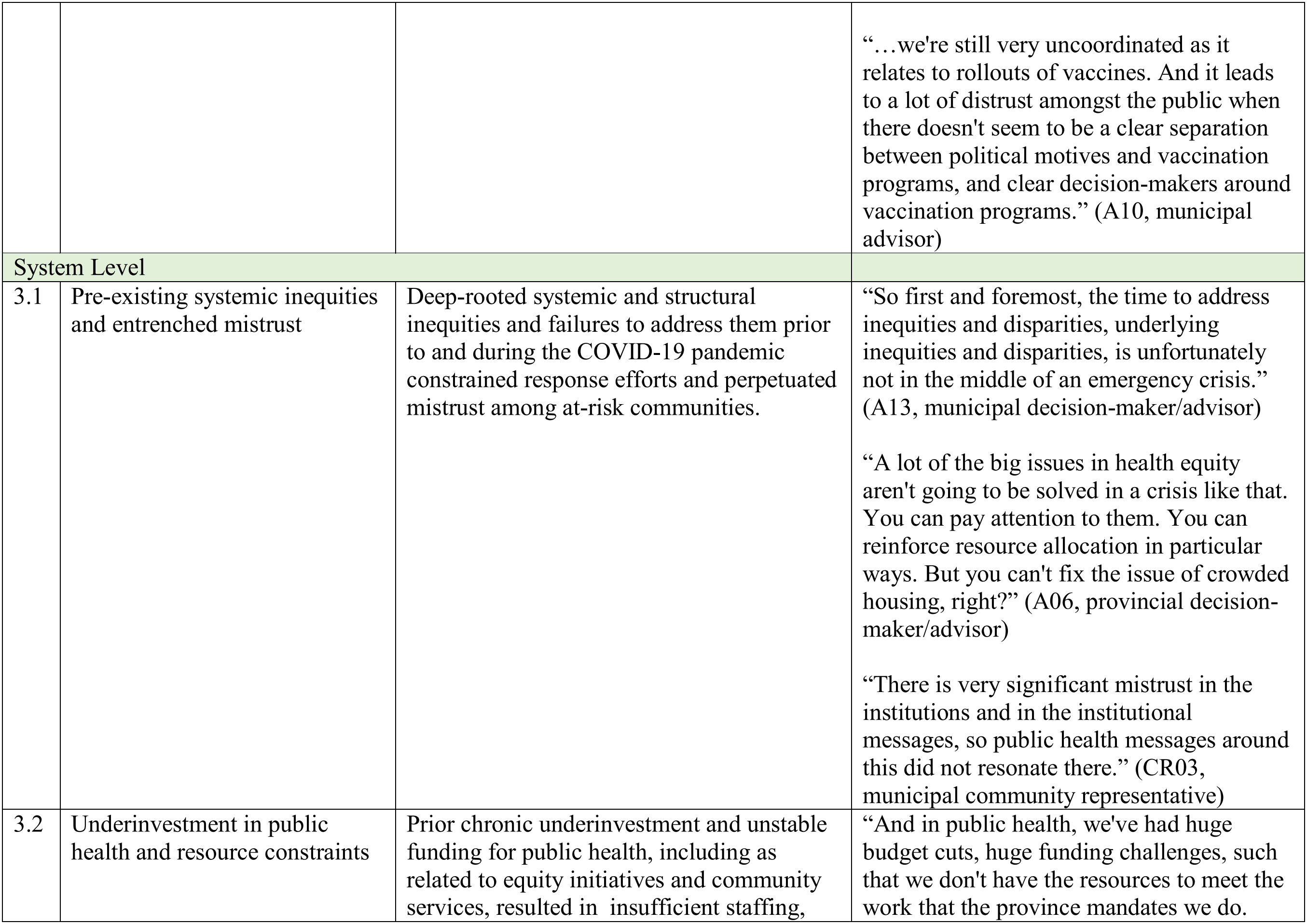
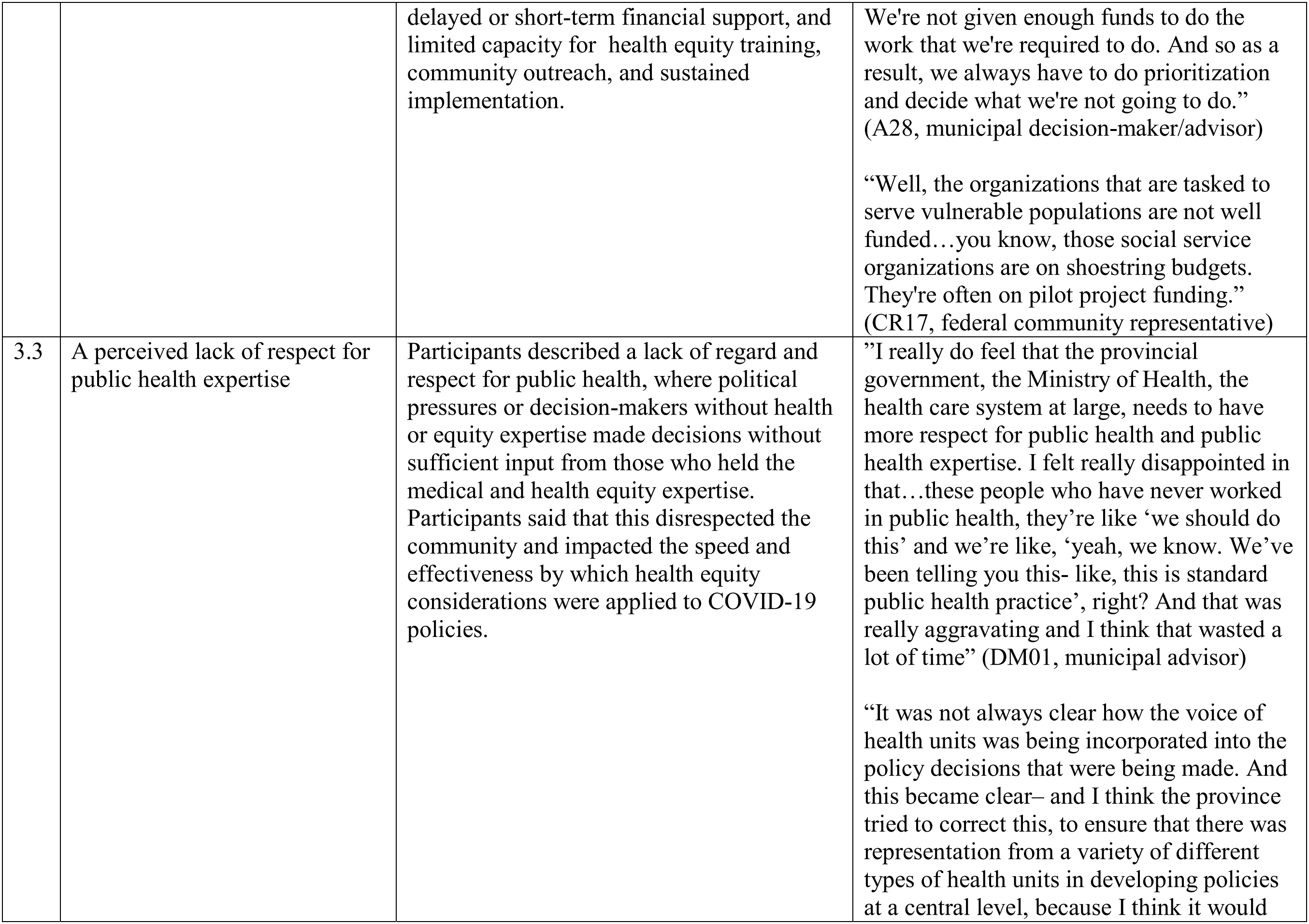
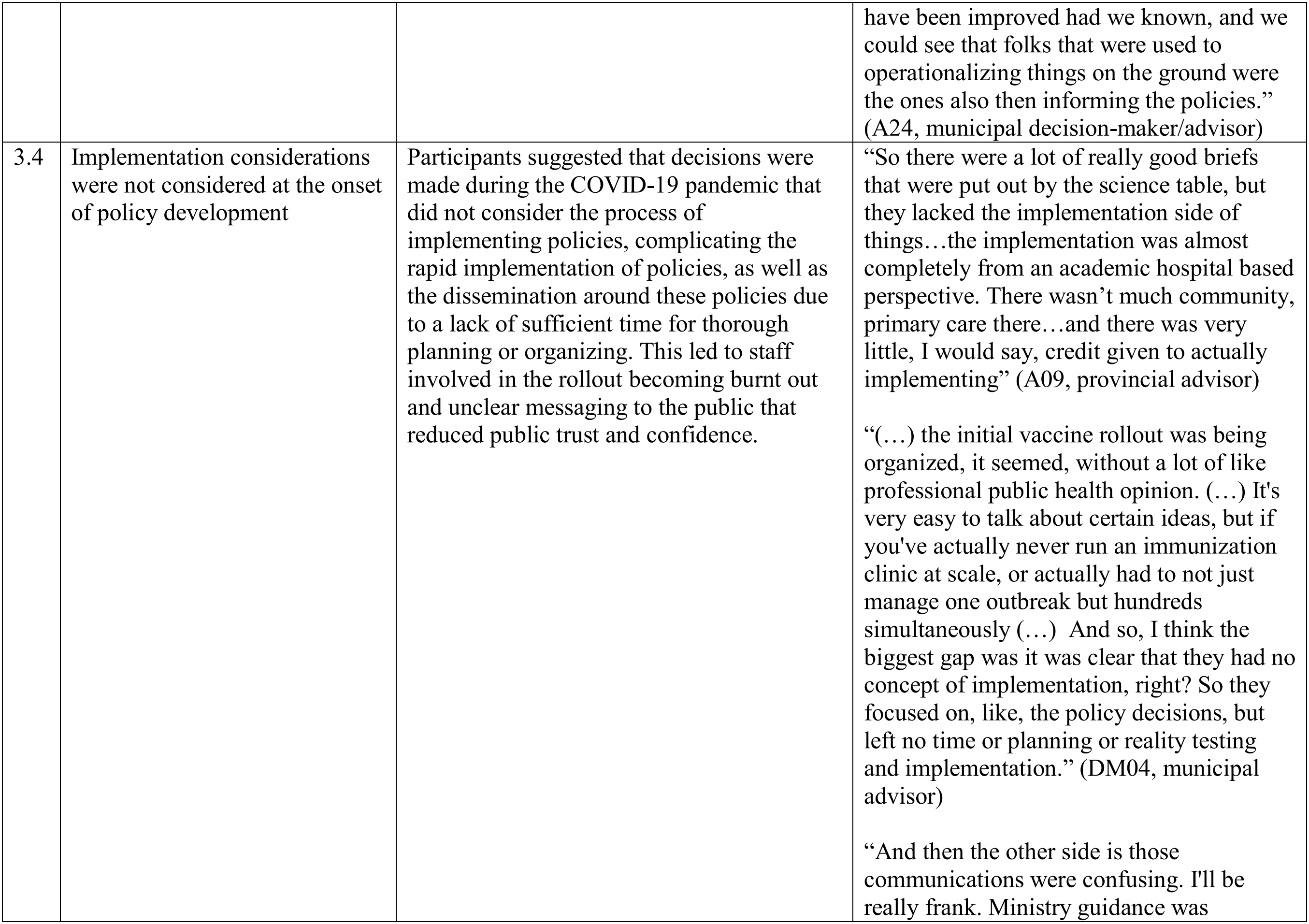
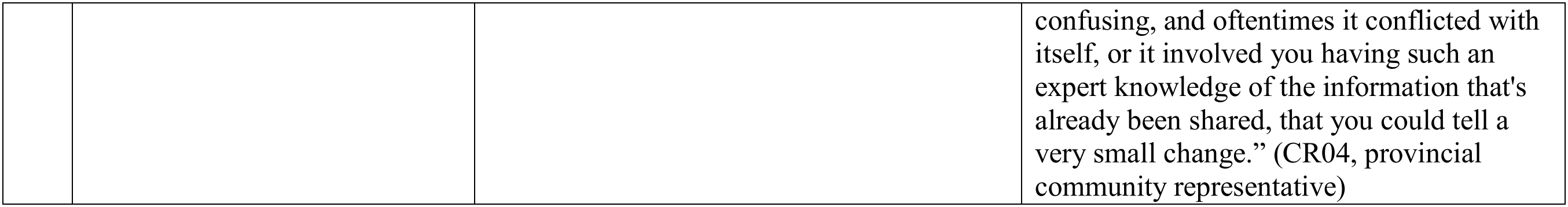
Barriers to Health Equity Integration into Policy Development and Implementation.

| **Theme** |  | **Theme Description** | **Example Quote(s)** |
|---|---|---|---|
| Individual Level |  |  |  |
| 1.1 | Limited diversity and understanding of lived experience among decision-makers | Limited demographic and experiential diversity of decision-makers coupled with a lack of contextual knowledge of the communities affected | “it's a very, like, White, privileged group making decisions. And you design a system for yourself and people like you. And so, they just don't know what they don't know. So the system is designed from their perspective to the needs of people like themselves.” (CR06, federal community representative)<br>“I think it's a lack of knowledge and understanding. Because the people who are always at– those decision people– the people who are sitting at those decision-making tables are not necessarily reflective of people who are coming from those communities or have awareness in terms of what their everyday lived experiences might be and the challenges that they have.” (A05, provincial advisor) |
| Organizational Level |  |  |  |
| 2.1 | Lack of disaggregated demographic data and infrastructure to support routine collection | Inadequate data systems and limited availability of disaggregated demographic and socioeconomic data, coupled with the absence of standardized equity variables, constrained the identification and monitoring of health inequities, leading to reliance on proxy measures and incomplete understanding of affected populations. | “the biggest gap we had throughout, and currently still, is we don't collect data on social determinants of health like race or ethnicity or any of that. Like we don't have that tied to our other data sources like vaccine.” (A01, provincial decision-maker/advisor)<br>“The data systems, the information systems in which to actually collect those information are not ours [public health units]. They are provincial. And the system that we were using at the outset of COVID is for the management of information regarding infectious disease cases, including COVID-19 cases, is a system that's been in place since 2005. In computer terms, I don't think I need to tell you how archaic that is… If you don't have the field to collect the data, you can't collect the data in any meaningful or useful way.” (DM06, municipal decision-maker/advisor) |
| 2.2 | Failure to leverage prior pandemic lessons and ongoing evidence | Failure to incorporate lessons from previous public health emergencies and evolving COVID-19 evidence led to repeatedly “restarting” responses with each pandemic wave, rather than building on approaches that had already proven effective | “Through subsequent waves of the pandemic, we would do something well, the next wave would come, and then we would start from scratch. We wouldn't necessarily— like, the thing that worked the last time, we didn't go back and do that again.” (A05, provincial decision-maker/advisor)<br>“I mean, we had influenza plans that were very clear of what the role of case and contact management, isolation, quarantine, all these things that– there's very– it was very clear. Like, 2019 WHO document that was talking about the non– like, public health measures for managing the pandemic….I didn't get a sense that we were following that.” (A18, municipal decision-maker/advisor) |
| 2.3 | Inconsistent and fragmented communication | Fragmented, limited, and sometimes contradictory messaging across government levels and public health authorities, alongside rapidly changing guidance, undermined the clarity and effectiveness of communications. | “One of the challenges I think in that was that we would often hear verbally something, and it would take 2 to 3 weeks to then receive it in writing– the memo. And over time, when things changed so frequently, health units would be concerned about operationalizing something they heard verbal direction on, because things would change. And so we wanted to see it in writing to know for sure that this was actually something that the province was intending to follow through with.” (A24, municipal advisor)<br>“None of the messaging coming out from the province matched what we were able to do– when they opened a new tranche of vaccine eligibility, we had just started the previous tranche, for example.” (A17, municipal advisor) |
| 2.4 | Lack of pre-existing relationships with community and procedures for bidirectional information exchange | Engagement with equity-deserving communities by decision-makers was often limited, ad hoc, or delayed, particularly at the onset of the COVID-19 response. Participants noted a lack of pre-established relationships, platforms or procedures to engage with community, which made it difficult to connect meaningfully in a rapidly evolving health emergency, given pressing time pressures | “The lack of communication with them [government]... Trustees and school board staff learned about government direction at the very same time that the general public learned of the direction, and it set up– It was a set up for our failure, to be perfectly blunt.” (CR15, provincial community representative)<br>“I think we could have initiated engagement partnerships sooner. I think that it was later in starting. I think it could have been more systematic in terms of not just one-off, "oh, we have an issue here, we need to engage them" but a broader, standing meetings where we cover multiple elements of the response and get input so that it's not one-offs.” (A24, municipal decision-maker/advisor)<br>“I mean, we tried to stay connected, but just because of how fast things were going, I feel like we did miss certain chances to be able to engage proactively with groups. And being able to lean in on different groups for their knowledge because again… we just don't have the existing connections to be able to reach out and ask for some of this stuff like really quickly.” (A03, federal decision-maker/advisor)<br>“We actually needed this infrastructure to exist in advance of the pandemic. I think a lot of that table was bringing together groups who, you know, we all work together, but we don't work together in that way. And so trying to find that common goal was a big barrier.” (CR04, provincial community representative) |
| 2.5 | Lack of accountability and transparency on the COVID-19 policy decision-making process | Actors at the municipal level perceived there to be limited transparency in decision-making processes and actors, unclear lines of accountability and responsibility (e.g., public health versus elected health officials), and limited clarity regarding how evidence and actor input were integrated into policy decisions. | “I think the real gap is that the province never outlined a decision-making process. Right? So we weren't– like, we're only told at the end of the line when a decision has been made, but not actually how it was made, who made it, or what the processes were for considering different options or alternatives.” (A19, municipal decision-maker/advisor)<br>“…we're still very uncoordinated as it relates to rollouts of vaccines. And it leads to a lot of distrust amongst the public when there doesn't seem to be a clear separation between political motives and vaccination programs, and clear decision-makers around vaccination programs.” (A10, municipal advisor) |
| System Level |  |  |  |
| 3.1 | Pre-existing systemic inequities and entrenched mistrust | Deep-rooted systemic and structural inequities and failures to address them prior to and during the COVID-19 pandemic constrained response efforts and perpetuated mistrust among at-risk communities. | “So first and foremost, the time to address inequities and disparities, underlying inequities and disparities, is unfortunately not in the middle of an emergency crisis.” (A13, municipal decision-maker/advisor)<br>“A lot of the big issues in health equity aren't going to be solved in a crisis like that. You can pay attention to them. You can reinforce resource allocation in particular ways. But you can't fix the issue of crowded housing, right?” (A06, provincial decision-maker/advisor)<br>“There is very significant mistrust in the institutions and in the institutional messages, so public health messages around this did not resonate there.” (CR03, municipal community representative) |
| 3.2 | Underinvestment in public health and resource constraints | Prior chronic underinvestment and unstable funding for public health, including as related to equity initiatives and community services, resulted in insufficient staffing, delayed or short-term financial support, and limited capacity for health equity training, community outreach, and sustained implementation. | “And in public health, we've had huge budget cuts, huge funding challenges, such that we don't have the resources to meet the work that the province mandates we do. We're not given enough funds to do the work that we're required to do. And so as a result, we always have to do prioritization and decide what we're not going to do.” (A28, municipal decision-maker/advisor)<br>“Well, the organizations that are tasked to serve vulnerable populations are not well funded…you know, those social service organizations are on shoestring budgets. They're often on pilot project funding.” (CR17, federal community representative) |
| 3.3 | A perceived lack of respect for public health expertise | Participants described a lack of regard and respect for public health, where political pressures or decision-makers without health or equity expertise made decisions without sufficient input from those who held the medical and health equity expertise. Participants said that this disrespected the community and impacted the speed and effectiveness by which health equity considerations were applied to COVID-19 policies. | ”I really do feel that the provincial government, the Ministry of Health, the health care system at large, needs to have more respect for public health and public health expertise. I felt really disappointed in that…these people who have never worked in public health, they’re like ‘we should do this’ and we’re like, ‘yeah, we know. We’ve been telling you this- like, this is standard public health practice’, right? And that was really aggravating and I think that wasted a lot of time” (DM01, municipal advisor)<br>“It was not always clear how the voice of health units was being incorporated into the policy decisions that were being made. And this became clear– and I think the province tried to correct this, to ensure that there was representation from a variety of different types of health units in developing policies at a central level, because I think it would have been improved had we known, and we could see that folks that were used to operationalizing things on the ground were the ones also then informing the policies.” (A24, municipal decision-maker/advisor) |
| 3.4 | Implementation considerations were not considered at the onset of policy development | Participants suggested that decisions were made during the COVID-19 pandemic that did not consider the process of implementing policies, complicating the rapid implementation of policies, as well as the dissemination around these policies due to a lack of sufficient time for thorough planning or organizing. This led to staff involved in the rollout becoming burnt out and unclear messaging to the public that reduced public trust and confidence. | “So there were a lot of really good briefs that were put out by the science table, but they lacked the implementation side of things…the implementation was almost completely from an academic hospital based perspective. There wasn’t much community, primary care there…and there was very little, I would say, credit given to actually implementing” (A09, provincial advisor)<br>“(…) the initial vaccine rollout was being organized, it seemed, without a lot of like professional public health opinion. (…) It's very easy to talk about certain ideas, but if you've actually never run an immunization clinic at scale, or actually had to not just manage one outbreak but hundreds simultaneously (…) And so, I think the biggest gap was it was clear that they had no concept of implementation, right? So they focused on, like, the policy decisions, but left no time or planning or reality testing and implementation.” (DM04, municipal advisor)<br>“And then the other side is those communications were confusing. I'll be really frank. Ministry guidance was confusing, and oftentimes it conflicted with itself, or it involved you having such an expert knowledge of the information that's already been shared, that you could tell a very small change.” (CR04, provincial community representative) |

**Table 2:**
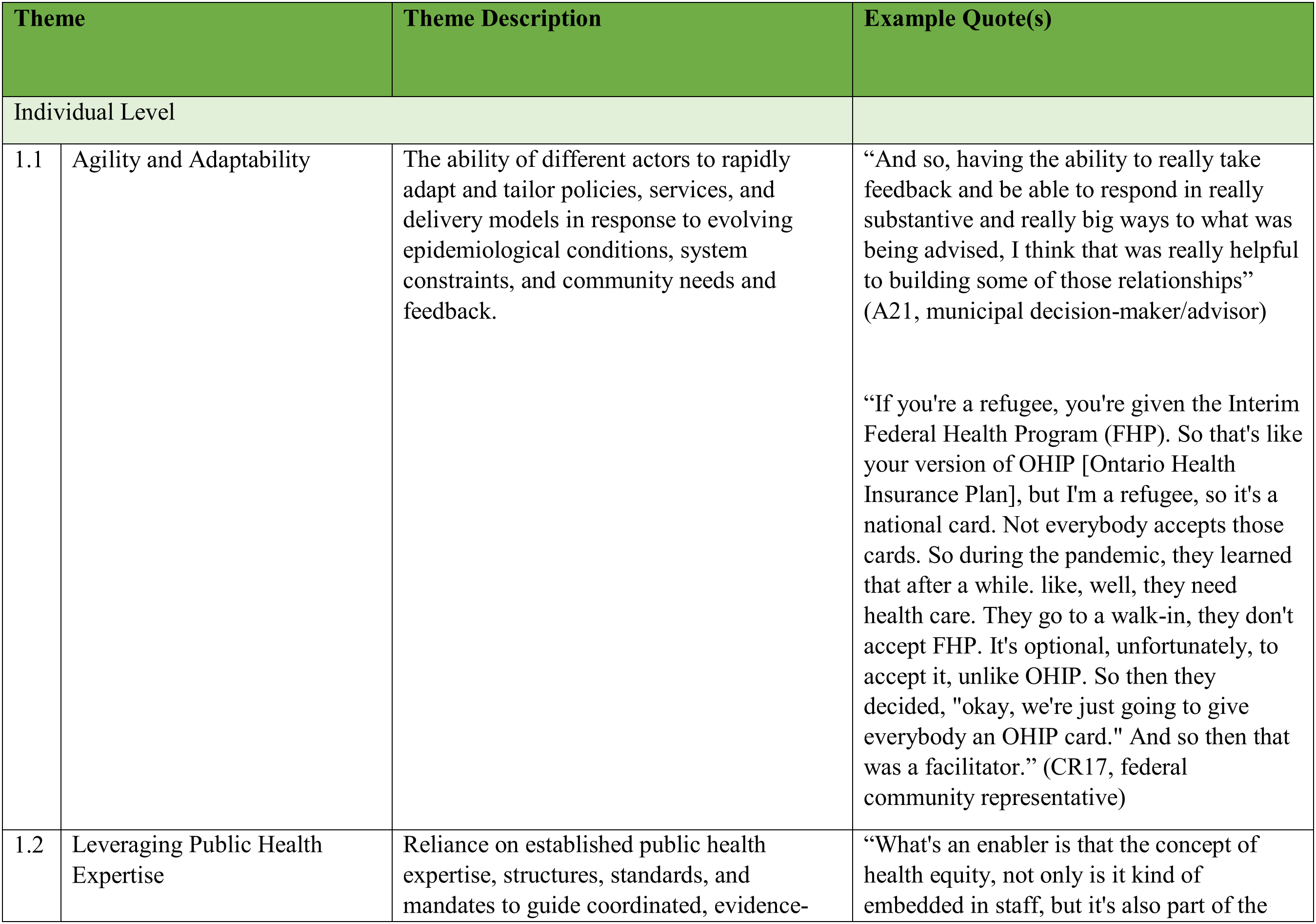
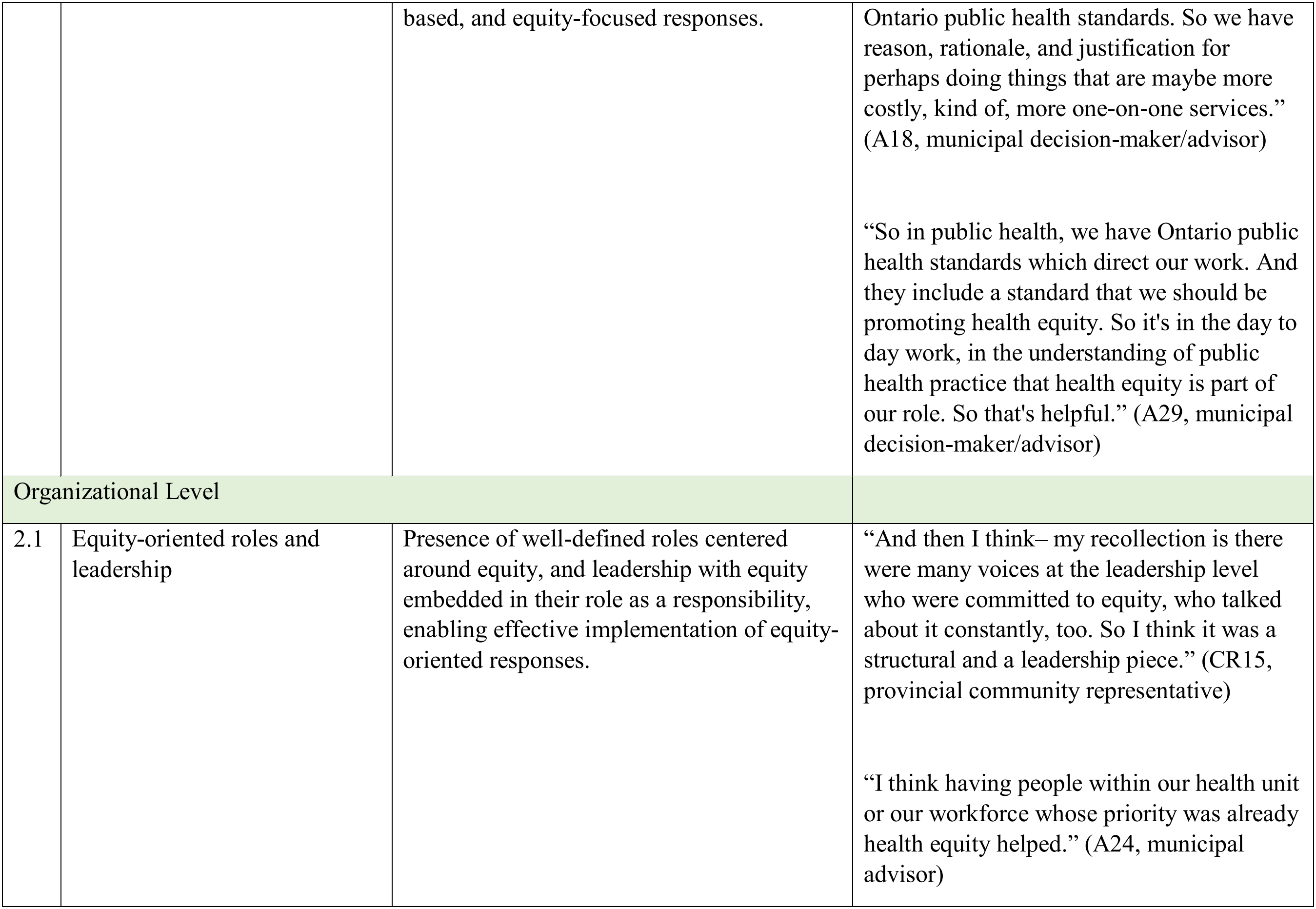
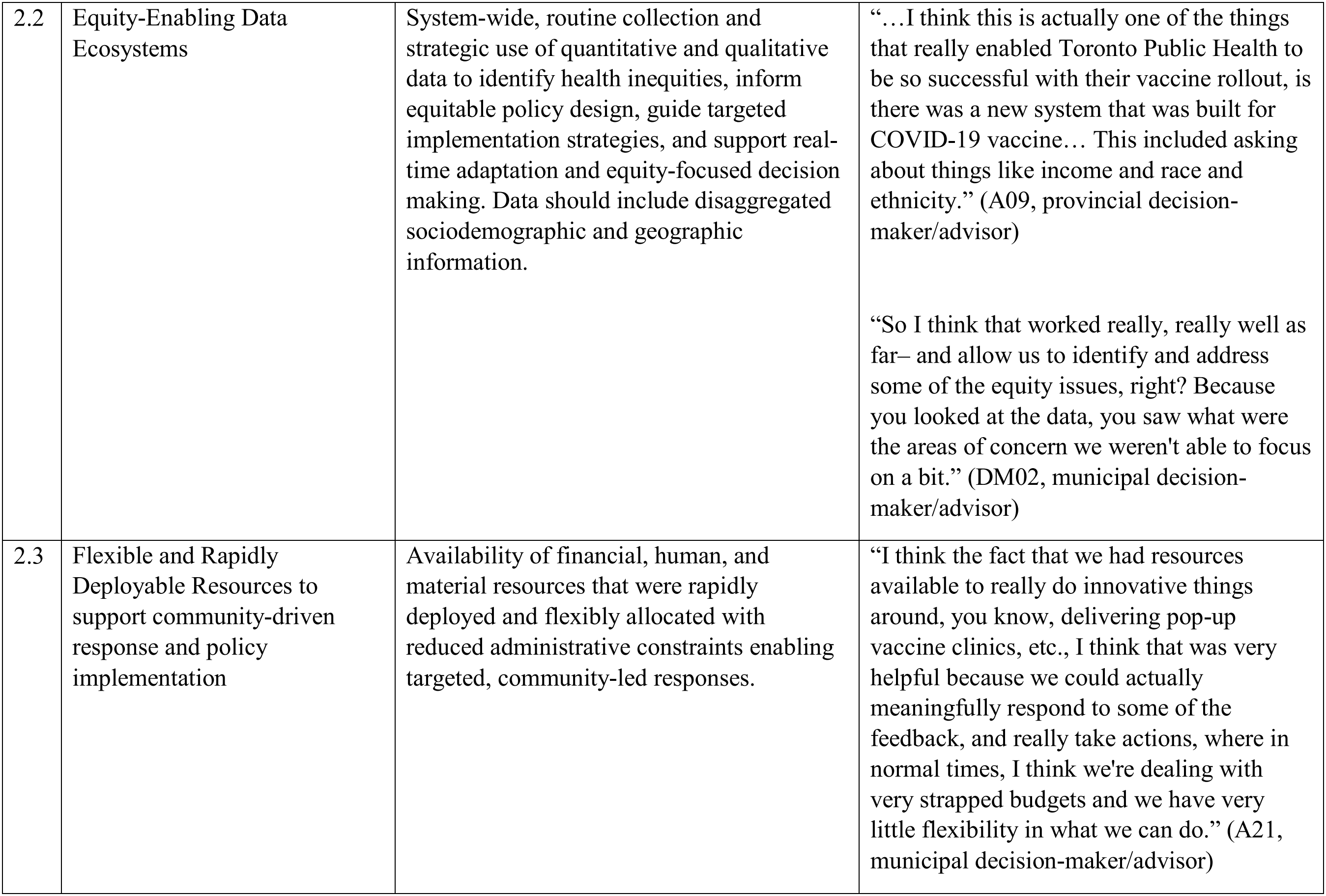
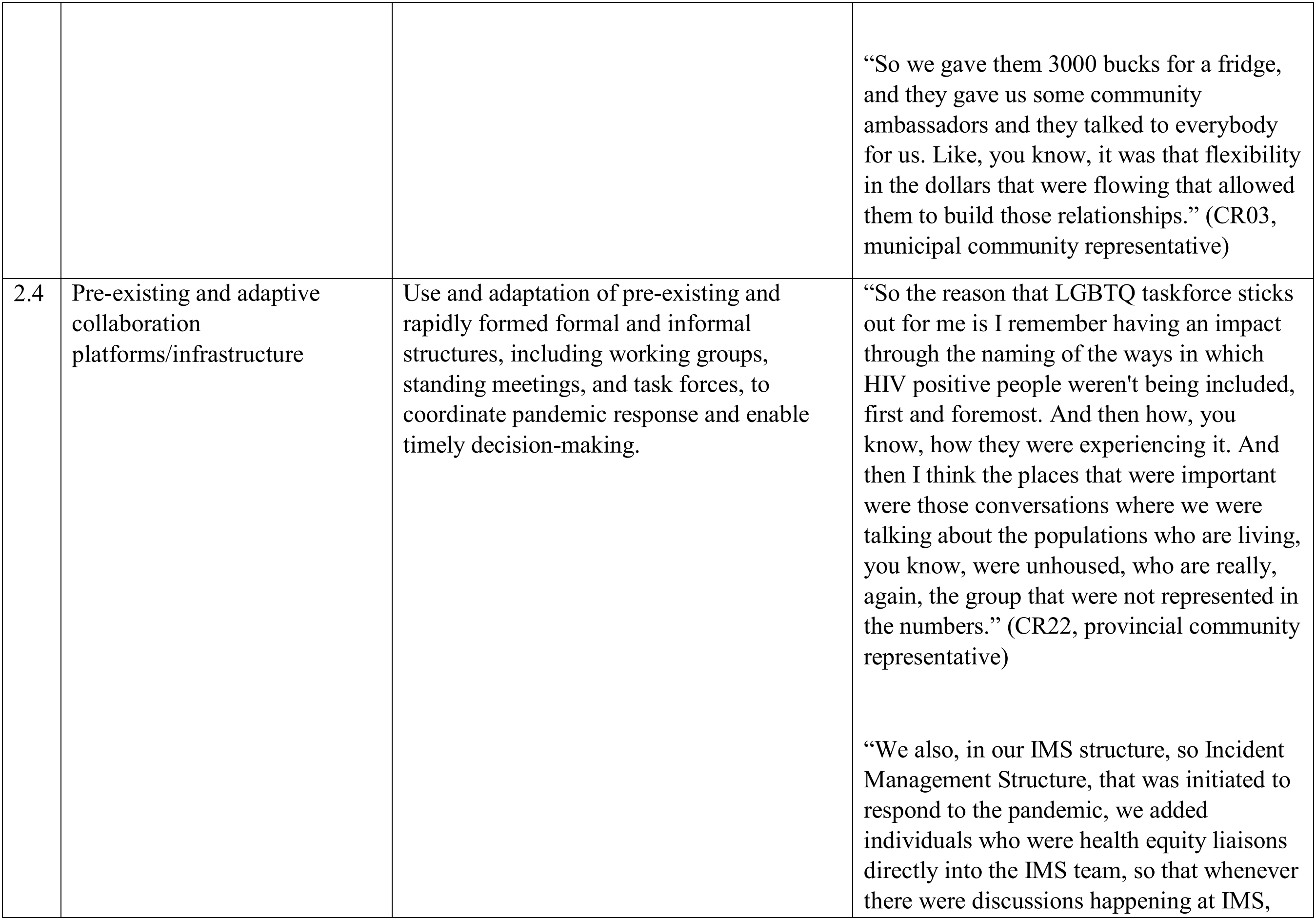
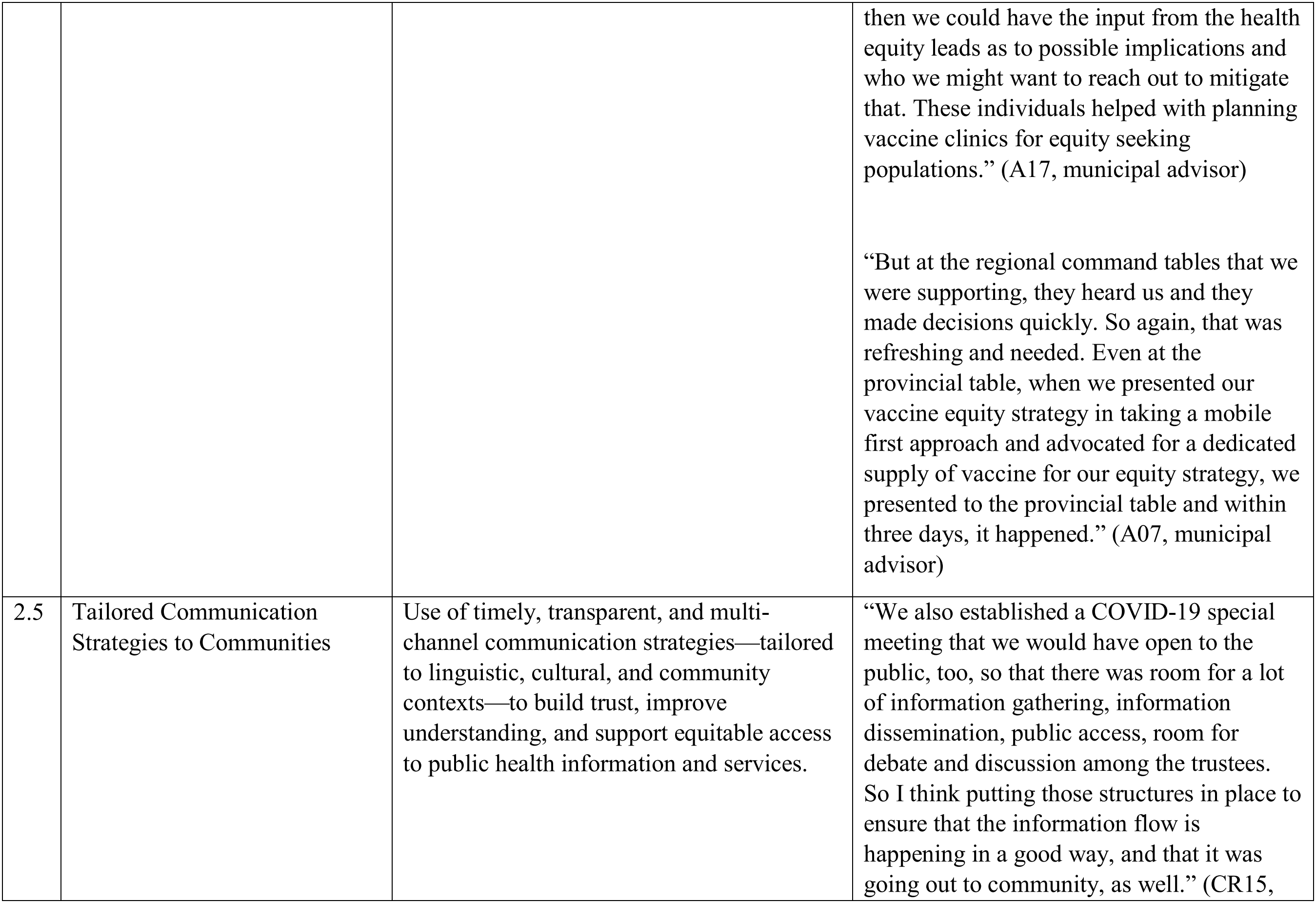
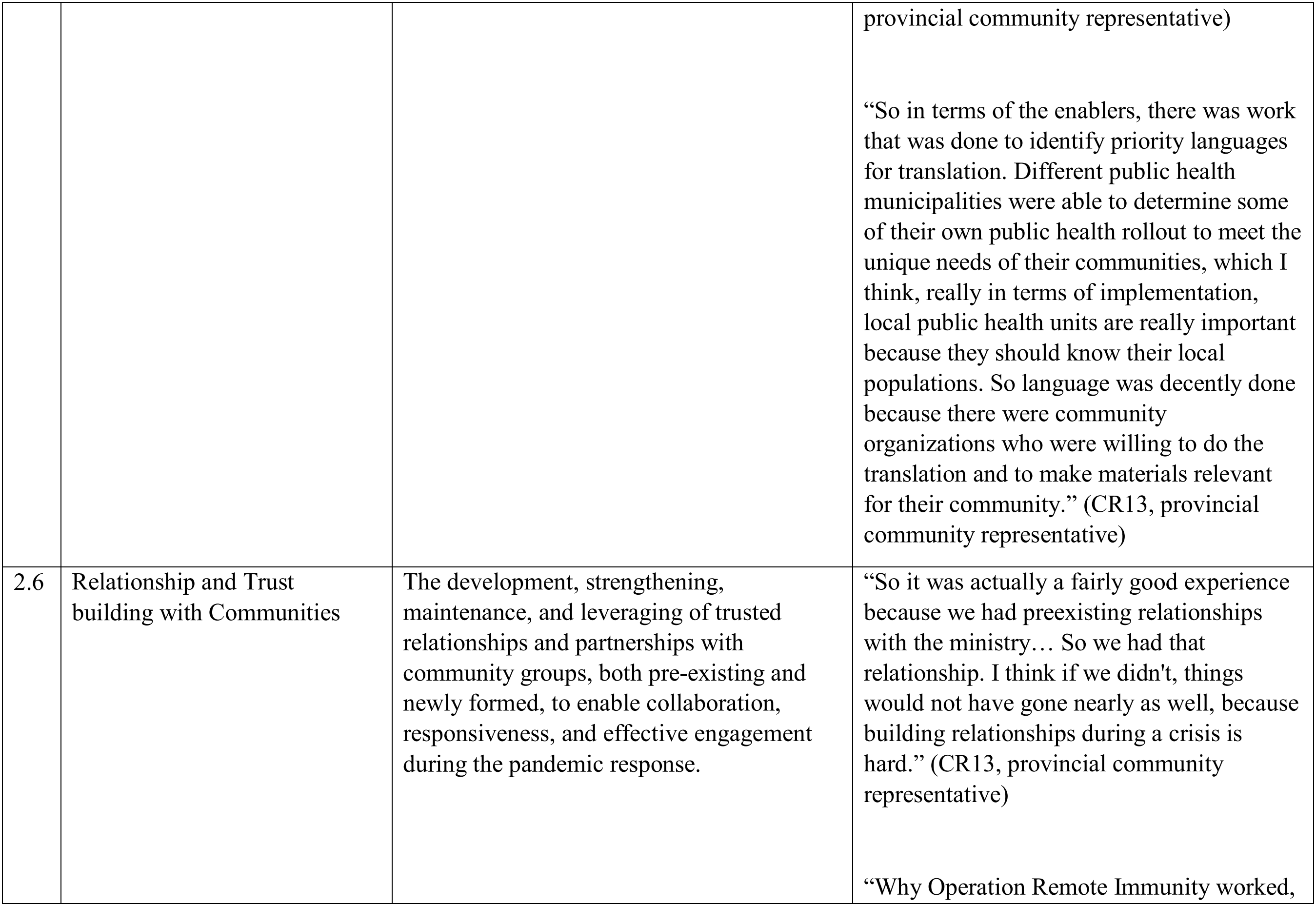
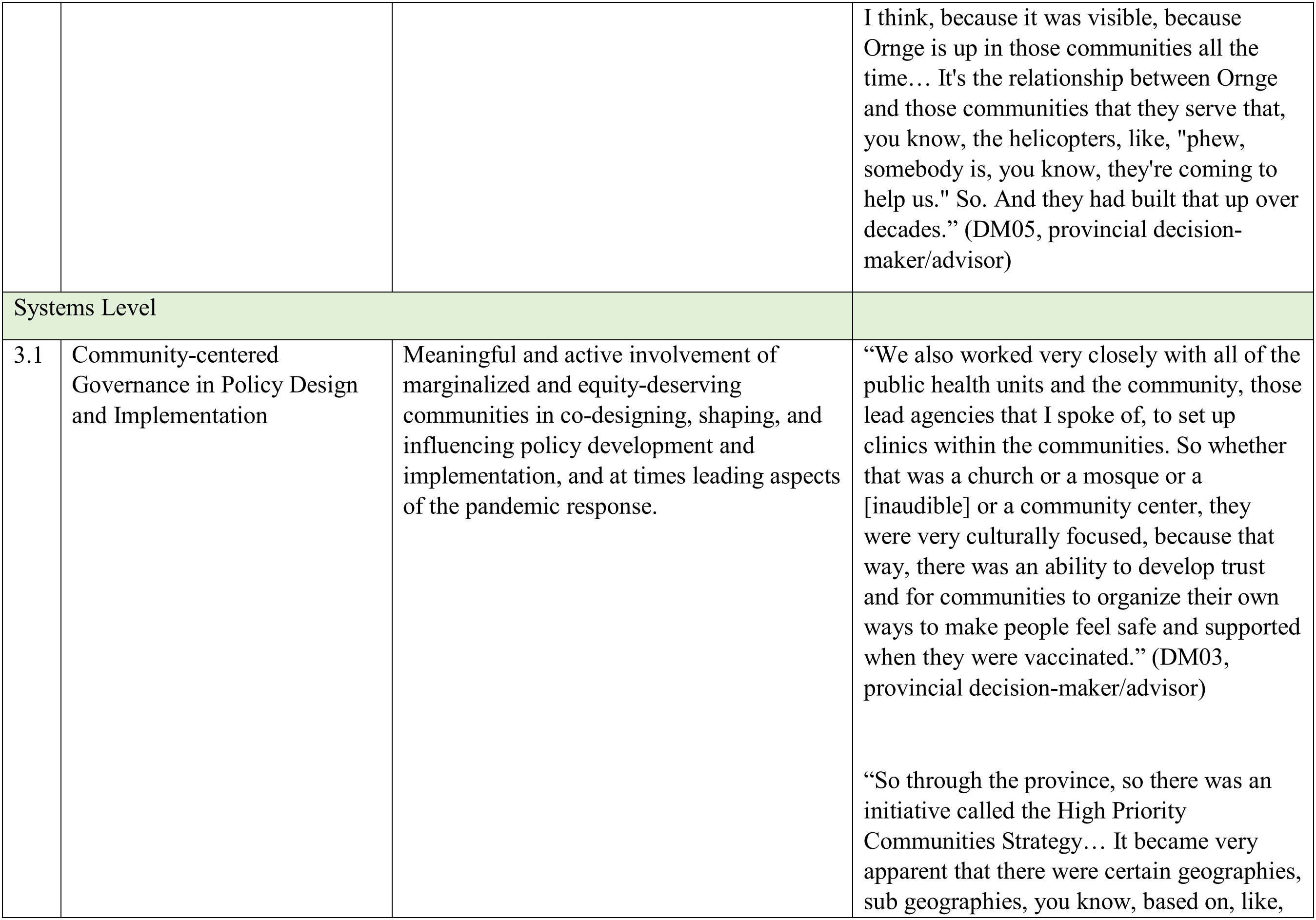
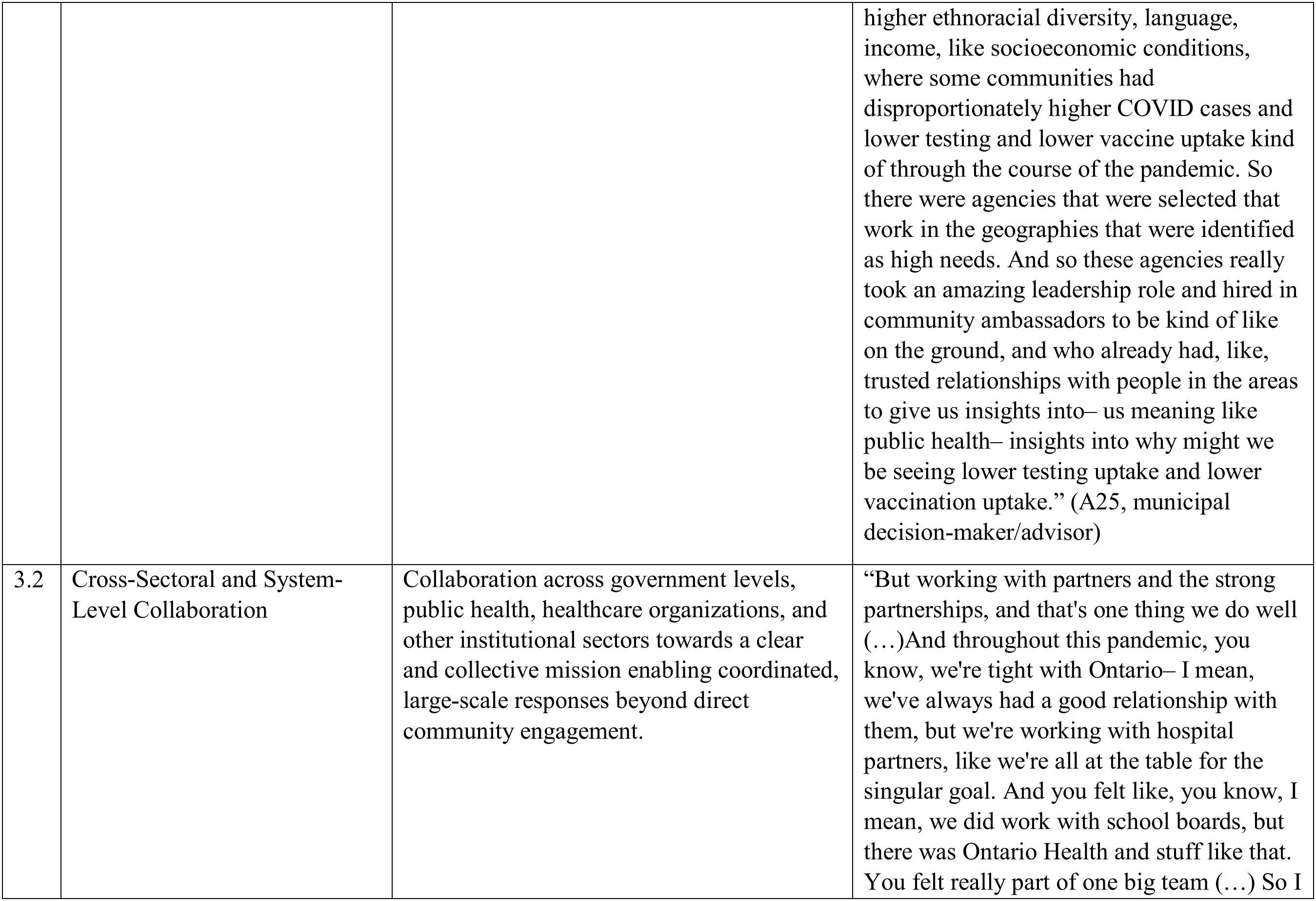
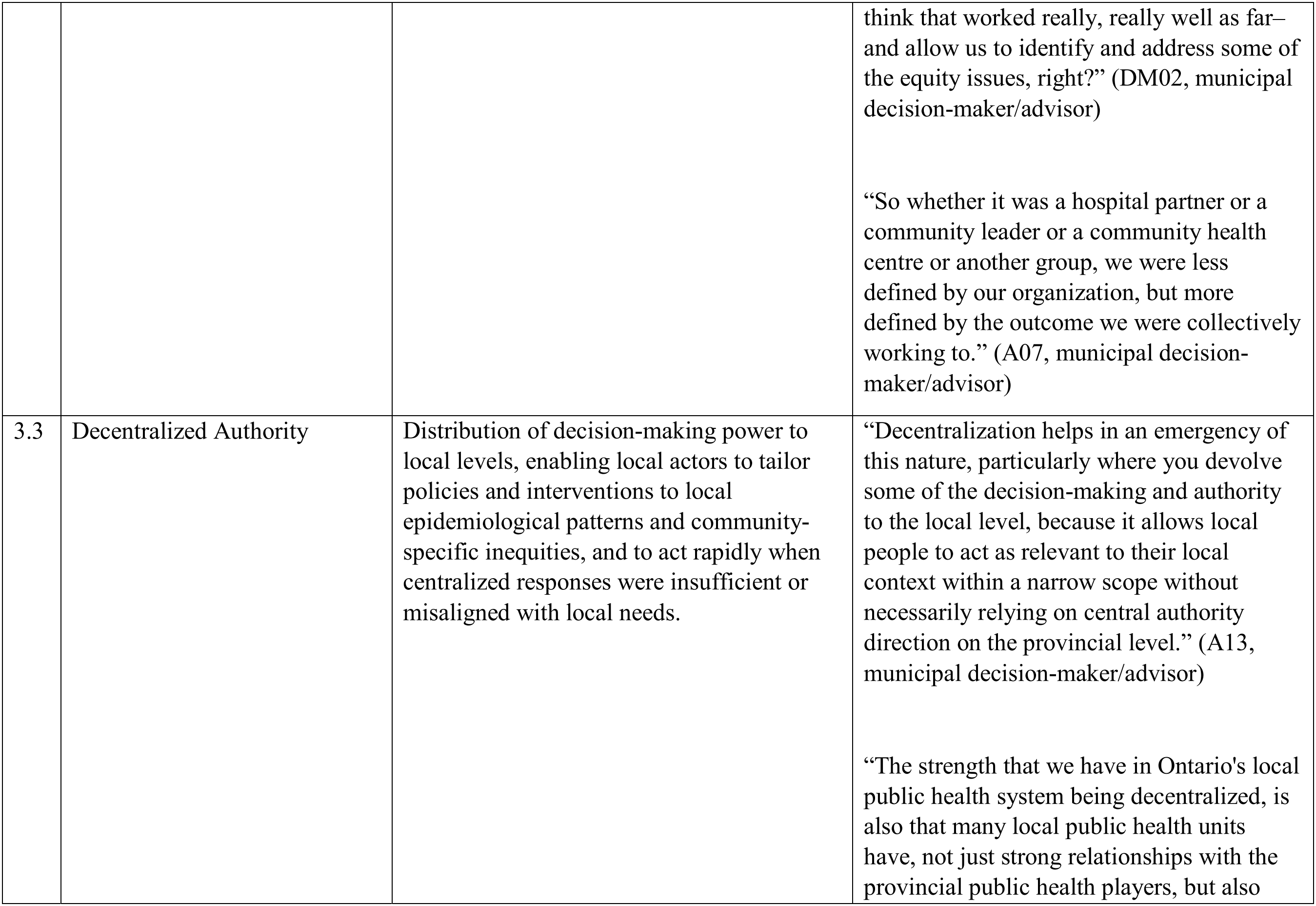
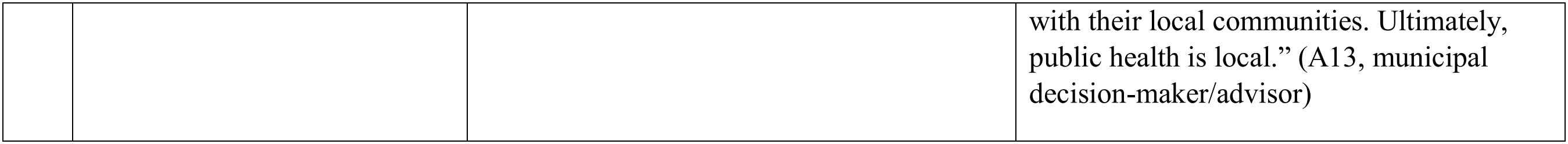
Facilitators to Health Equity Integration into Policy Development and Implementation.

### Recommendations for future equity-rooted policy development and implementation

Participants provided thirteen recommendations to future equity-rooted policy development and implementation. These are outlined in Table 3 categorized within: 1) diverse, equity-informed leadership in decision-making; 2) community engagement, trust and accountability; 3) public health governance, planning and preparedness; 4) data, evidence and learning systems; 5) structural equity and societal resilience; 6) accessible communication and knowledge mobilization.

**Table 3:** Participant recommendations to support equitable response in future health emergencies.

| **Theme** | **Recommendations for health equity integration into public health policy decision making** |
|---|---|
| Diverse, equity-informed leadership in decision-making | ▯ Increase representation and equity training in leadership to ensure decision-makers are aware of the populations and contexts they serve<br>▯ Take intentional action to increase diversity and perspectives present in tables and taskforces. Include different sectors, voices and perspectives in the various structures of decision-making and remove barriers to participation |
| Community engagement, trust, and accountability | ▯ Build and measure trust through continuous community engagement<br>▯ Establish and implement structures to formalize policy co-development with communities, particularly those experiencing health inequities. This should include processes of consultation and follow-up to show how the feedback was used; and co-design of interventions to implement policies.<br>▯ Center equity and equity-deserving populations in public health work and processes, including identifying the needs and preferred methods of engagement of equity-deserving populations |
| Public health governance, planning, and preparedness | ▯ Prepare future emergency response plans that can be quickly adapted and mobilized. Run scenarios and periodically review the plans to ensure they are implementable. Ensure the plans integrate an equity lens throughout.<br>▯ Identify frameworks, guidelines, strategies, processes governance and structures for equity-rooted government decision making<br>▯ Respect and leverage public health expertise by involving public health professionals in emergency decision-making, planning and implementation. |
| Data, evidence, and learning systems | ▯ Improve data infrastructure and tools to allow for the routine collection of sociodemographic data that can reveal social and structural inequities and allow for prioritized response. Data systems should also be optimized for case management and contract tracing and should be informed by equitable frameworks on data collection and use. |
| Structural equity and societal resilience | ▯ Dismantle inequitable structures and systems outside of the context of a health emergency<br>▯ Strengthen societal emergency preparedness, including the functions required to support at-risk populations (e.g., housing, caregiving, workforce resilience) |
| Accessible communication and knowledge mobilization | ▯ Develop processes to ensure public health messaging is clear, accessible (e.g., plain language, translated into various languages), consistent (including across health system actors)<br>▯ Develop key messages and identify communication channels in collaboration with community organizations and equity-deserving groups |

## DISCUSSION

The central finding is that Ontario did not initially operationalize health equity principles that were well established from earlier emergencies.^35^ Equity-rooted decisions in Ontario were often introduced after unequal impacts became visible.

Our study confirms that public health expertise and prior preparedness plans were not consistently positioned to guide decision-making amid political pressures and rapidly changing evidence. “Data invisibility” further contributed to delayed action; efforts to collect demographic data were championed by community groups and later scaled to a province-wide approach, contributing to the ultimate success of tailored vaccine interventions.^17^ Experts also described chronic underinvestment in public health, including antiquated data infrastructure held at the provincial, rather than municipal level, which impacted timely surveillance or monitoring.^36, 37^ Community relationships, which are critical for operationalizing pandemic policies from ‘blanket’ policies into tailored, culturally-relevant efforts, were not established in advance, despite the call for such structures in public health frameworks.^38–43^ Our findings underscore that systemic inequities cannot be solved in the midst of a crisis; this is a lesson repeatedly learned with every infectious disease outbreak, and yet in the recent COVID-19 event, these prior lessons were not sufficiently adhered to, particularly in the early response.^44, 45^

The increased focus on health equity in the vaccine prioritization response (specifically in the second round of vaccine rollout) compared to public health measures may be due to various factors. Vaccine allocations were determined by leveraging established processes including established advisory committees and NACI’s prioritization framework which explicitly considered ethics, equity, feasibility and acceptability.^46, 47^ In contrast, equity considerations for public health measures such as masking and gathering restrictions required balancing broad population health protections against disproportionate impacts that could widen inequities, which are difficult to measure and quantify. Scholars describe this as the principle of proportionality, which dictates that potential public health benefits should be balanced against risks of harms and infringement on civil liberties; notably, this principle was cited by the Canadian government as a factor that guided policy decision making.^47, 48^ Additionally, vaccines are a resource that can be allocated, whereas public health measures require widespread behaviour change, adherence, and population buy-in. While both policy types require implementation supports to optimize effectiveness, the strategies required to support adherence to public health measures are different and more difficult to implement. First, the impacts of an emergent infectious disease pandemic extend beyond the public health purview and impact occupational, educational, financial, political, and other domains; this makes it less clear on which actors ultimately should be responsible for designing and implementing the policies. Second, strategies to equitably implement public health measures require significant changes to social and economic systems (e.g. paid sick leave, income replacement, temporary housing) as compared to vaccine-strategies of mobile clinics and culturally-tailored health education, which fall within the purview of public health).^10, 21, 49–52^

This study has limitations. The full range of intersecting and lived experience among community groups may have not been captured; Indigenous participants and organizations were not included and the findings should therefore not be interpreted as representing Indigenous-led pandemic response or sovereignty.^25^ Interviews were conducted nearly one year after the COVID-19 pandemic was declared no longer a public health emergency of international concern, which introduces the possibility of recall bias.^53^

In conclusion, Ontario’s COVID-19 response demonstrates that health equity can be advanced during an emergency, but that doing so reactively is slower, less consistent, and potentially less effective than enacting these considerations upfront. The central preparedness challenge is to establish knowledge about unequal pandemic impacts into implementable actions and supports that can be simulated in advance and activated immediately. Doing so allows for consistency with proportionate universalism in that public health policies should aim to maximize universal impact while being delivered with a scale and intensity that is proportionate to need and consideration of pre-existing inequities.^54^

## Data Availability

Due to the sensitive and potentially identifying nature of the qualitative interviews, raw transcripts cannot be made publicly available. Codebook can be made available by the corresponding author upon reasonable request.

